# Uncoupling of Subjective Complaints and Objective Performance: Multicenter Validation of the QuickCog Scale as a Robust Pre-MCI Screening Tool

**DOI:** 10.64898/2026.11.30.26369273

**Authors:** Pengxu Wei, Jingping Shi, Hongling Shi, Hui Zeng, Xiujun Ren, Xinzhu Xing, Ying Wang, Xinxin Wang, Jingyun Lv

**Author notes:** Corresponding author: Pengxu Wei, No.1 Ronghua Middle Road, Beijing Economic-Technological Development Area, Beijing 100176, P. R. China.

## Abstract

**Background:** Alzheimer’s disease pathology and subtle cognitive decline begin years before mild cognitive impairment (MCI), yet validated objective screening tools for this pre-MCI window remain scarce. Subjective cognitive decline (SCD) is widely used for risk stratification but relies on self-perception and poorly aligns with measurable performance. We aimed to validate the QuickCog screener for pre-MCI detection and evaluate its concordance with SCD.

**Methods:** In a study of 602 adults, we evaluated QuickCog’s internal consistency, construct and concurrent validity, test–retest reliability, and regression-based normative modelling. Associations with demographic and psychosocial factors were compared with the Montreal Cognitive Assessment (MoCA). Concordance between objective scores (QuickCog and MoCA total and delayed recall) and SCD-9 ratings was assessed using Spearman correlations (bivariate and partial, adjusted for age, education, and depressive symptoms, using multiple imputation and Bonferroni correction).

**Results:** QuickCog demonstrated robust psychometric properties, with internal consistency and construct validity comparable to MoCA, alongside strong concurrent validity. Its scores were less influenced by geographic variation and depressive symptoms than MoCA, and its calibrated item difficulty improved discriminative capacity in high-functioning cohorts. Bivariate analyses showed significant inverse correlations between objective cognitive scores and SCD-9 (ρ range −0.32 to −0.27; all p<0.001). However, after covariate adjustment, partial correlations attenuated to null (ρ range −0.10 to −0.05; all adjusted p>0.10), indicating minimal concordance between objective performance and subjective complaints.

**Conclusions:** QuickCog is a robust tool optimized for detecting subtle pre-MCI deficits. The discordance between objective and subjective measures confirms they capture distinct clinical constructs, proving self-reports alone are insufficient. Combining brief objective screening with subjective evaluation optimizes early identification and enables timely preventive interventions.

**ClinicalTrials.gov identifier:** NCT05014893

## 1. Introduction

Alzheimer’s disease (AD) is the leading cause of dementia worldwide, imposing a substantial clinical and socioeconomic burden.^1^ Given that disease-modifying interventions are most effective when initiated before irreversible neurodegeneration occurs, identifying and modifying risk factors during the earliest stages of cognitive decline is a critical public health priority.^2,3^

The cognitive trajectory of AD typically progresses from cognitively unimpaired states through a transitional phase of subtle decline to mild cognitive impairment (MCI), and ultimately to dementia.^4–6^ Although MCI has traditionally served as the primary target for early intervention, pathological amyloid and tau accumulation, along with insidious cognitive deterioration, often begin years before MCI criteria are met.^7–11^ Consequently, the pre-MCI stage represents a vital window for preventive strategies. However, validated, objective screening tools tailored to this subtle decline remain scarce. While subjective cognitive decline (SCD) is frequently used to identify at-risk individuals, it relies on self-perception rather than measurable performance, and its alignment with objective cognitive status remains poorly characterized in the literature. Moreover, widely used brief screeners such as the Montreal Cognitive Assessment (MoCA) are optimized for detecting established MCI and may lack the sensitivity required to capture the milder deficits characteristic of pre-MCI.^12^

To address this gap, the Quick-Cog test (QuickCog) was developed as a brief, multidomain objective assessment specifically calibrated for the pre-MCI phase. In this study, we systematically evaluated the psychometric properties of the QuickCog and examined its concordance with SCD. By validating an objective, sensitive screening instrument for early cognitive changes, this work aims to facilitate more accurate identification of individuals who may benefit from timely preventive interventions.

## 2. Methods

### 2.1 Participants

To ensure geographic diversity, study sites were established in four cities spanning major regions of China: Beijing (North), Nanjing (East), Changsha (Central), and Kunming (Southwest). Participants were recruited through public advertisements, community outreach events, and referrals from enrolled individuals. Eligibility criteria included: (1) age 18 years or older; (2) Chinese residency with fluent Mandarin proficiency; (3) self- or informant-reported independence in basic activities of daily living (ADLs); and (4) ability to walk independently within the community. Exclusion criteria included: (1) history of severe neurological disorders (e.g., stroke, Parkinson disease, or epilepsy); (2) history of major psychiatric disorders (e.g., schizophrenia or bipolar disorder); (3) presence of significant systemic diseases (e.g., uncontrolled cardiovascular, respiratory, or metabolic conditions); and (4) any comorbidity or concomitant medication that could confound cognitive assessment. The Institutional Review Board of Beihang University approved the study protocol (ClinicalTrials.gov identifier: NCT05014893). All participants provided written informed consent.

To account for intercity demographic heterogeneity, each site targeted enrollment of at least 100 participants, consistent with the recommendations of the Consensus-based Standards for the Selection of Health Measurement Instruments (COSMIN) for psychometric validation studies. This sample size supports adequate item-response coverage and meets the criteria for a "very good" methodological quality rating according to COSMIN guidelines.^13^ For test-retest reliability assessment, the sample size was calculated using the exact F-distribution method for intraclass correlation coefficients (ICCs).^14^ Assuming a null hypothesis of ICC ≤ 0.60 vs an alternative of ICC = 0.80 (1-sided α = .05, power = 0.80, with 2 ratings per participant), power analysis indicated a minimum requirement of 39 participants; accounting for a 15% anticipated attrition rate, the target enrollment was set at 46 participants.

### 2.2 Assessment

All participants completed a standardized assessment battery that included: (1) cognitive screening with the Mandarin Chinese versions of the Montreal Cognitive Assessment (MoCA) and the QuickCog; (2) subjective cognitive evaluation using a single-item worry question ("Do you feel your memory is becoming worse?")^15^ and the 9-item Subjective Cognitive Decline Questionnaire (SCD-9);^16^ (3) depressive symptom screening with the Patient Health Questionnaire-9 (PHQ-9);^17^ (4) self-rated visual acuity on a 3-level scale (excellent/good, fair, or poor/very poor);^18^ (5) physical function assessments comprising the Timed Up and Go Test, 30-Second Chair Stand Test, and 4-Stage Balance Test; and (6) a 12-item fall risk questionnaire.^19^

All assessments were administered by study-trained investigators. Each participant completed the full battery within a single session, with all cognitive tests administered by the same examiner.

For items that appeared in both the MoCA and QuickCog, responses from a single administration were scored separately toward each instrument’s total score.

To account for the influence of educational attainment on cognitive screening performance, one point was added to the raw MoCA total score (if <30) for participants with 12 or fewer years of education.^12^ An education-adjusted MoCA score <25 was used as the cutoff to indicate cognitive impairment (MCI or worse).

### 2.3 Data Analysis

Results are presented as point estimates with 95% confidence intervals (CIs). Internal consistency was evaluated using Cronbach *α*. Associations between continuous and categorical variables were examined using Spearman rank correlation and *χ²*/Fisher exact tests, respectively. Test–retest reliability was assessed using a 2-way mixed-effects model for absolute agreement (ICC[3,1]). ICC estimates with 95% CIs were interpreted according to established thresholds: <.50 (poor), .50–.74 (moderate), .75–.89 (good), and ≥.90 (excellent).^20^ Missing data were assumed to be missing at random and handled using multiple imputation by chained equations (m = 100). Potential nonlinear associations between demographics and cognitive scores were examined using multivariable linear regression with restricted cubic splines.

Statistical analyses were performed using R software (version 4.5.2). A 2-sided *P* < .05 was considered statistically significant.

## 3. Results

### 3.1 Demographics

A total of 602 participants were enrolled from August 1, 2021, through September 30, 2022 across four study cities: Beijing (n = 301), Nanjing (*n* = 101), Changsha (*n* = 100), and Kunming (*n* = 100). The sample comprised 241 men and 361 women, with a mean (SD) age of 50.6 (21.8) years (range, 18–93) (**Table 1**). Education data were available for 584 participants (missing for 18 [3.0%]); among these, mean (SD) educational attainment was 12.4 (4.4) years (range, 0–21). The 584 participants were categorized based on education-adjusted MoCA scores using the established cutoff of <25 to indicate cognitive impairment (MCI or worse) (**Table 2**).

**Table 1.** Baseline Characteristics of the Study Population.

| Variable | Overall (N=602) |
|---|---|
| Age, y, mean (SD) | 50.6 (21.8) |
| Sex — No. (%)<sup>a</sup> |  |
| Male | 241 (40) |
| Female | 361 (60) |
| City — No. (%) |  |
| Beijing | 301 (50) |
| Nanjing | 101 (16.8) |
| Kunming | 100 (16.6) |
| Changsha | 100 (16.6) |
| Years of education, yr, mean (SD)<sup>b</sup> | 12.4 (4.4) |
| Data available — no. | 584 |
| Missing — no. (%) | 18 (3.0) |
| MoCA raw total score, mean (SD) | 24.5 (4.1) |

Abbreviation: MoCA, Montreal Cognitive Assessment.
<sup>a</sup> Percentages are calculated based on total N = 602.
<sup>b</sup> Mean calculated from 584 participants with complete data.

**Table 2.** Characteristics of Participants Stratified by Education-Adjusted MoCA Score.

| Characteristic | MoCA <25 (n=226) | MoCA ≥25 (n=358) | *P* Value\* |
|---|---|---|---|
| Age, y† | 63.2 (14.5) | 41.9 (21.7) | <.001 |
| Range | 18–93 | 18–84 |  |
| Education, y† | 9.8 (4.2) | 14.1 (3.6) | <.001 |
| Range | 0–20 | 5–21 |  |
| Sex, No. (%) |  |  | 0.62 |
| Male | 95 (42.0) | 143 (39.9) |  |
| Female | 131 (58.0) | 215 (60.1) |  |

Abbreviation: MoCA, Montreal Cognitive Assessment.
*P* values for between-group comparisons: *χ<sup>2</sup>* test for categorical variables, Mann–Whitney U test for continuous variables.
†Data are mean (SD). Education data missing for 18 participants (3.0%).

### 3.2 Reliability

The QuickCog demonstrated good internal consistency, with a standardized Cronbach *α* of .80 (95% CI, .77 to .83). For comparison, the MoCA showed a standardized α of .78 (95% CI, .73 to .81) in the same sample (*n* = 602). Both instruments comprise 24 items, although the content and cognitive domains assessed differ. The standardized *α* is reported because QuickCog items incorporate heterogeneous response formats (binary, ordinal, and time-related ratings).

Test–retest reliability was assessed in a subgroup of 46 participants (23 men; age range, 18–27 years) who completed both instruments at 2 time points separated by approximately 1 month (mean [SD] interval, 28.3 [1.9] days; range, 25–31 days). Baseline characteristics of this subgroup included a mean (SD) MoCA raw score of 27.4 (1.9) (range, 24–30) and a mean (SD) educational attainment of 17.0 (2.5) years (range, 13–21). All follow-up assessments were administered by the same investigator who conducted baseline testing to minimize interrater variability.

Both instruments exhibited significant practice effects: mean QuickCog scores increased from 24.8 (2.2) at baseline to 26.4 (2.1) at follow-up (mean change, +1.54 [1.99] points; *t*(45) = 5.23, *P* < .001; Cohen *d* = 0.78; 95% CI, 0.44 to 1.10), and mean MoCA scores increased from 27.4 (1.9) to 28.0 (1.3) (mean change, +0.63 [1.89] points; *t*(45) = 2.26, *P* = .029; Cohen d = 0.33; 95% CI, 0.04 to 0.63).

After adjusting for practice effects by subtracting the group-level mean change from follow-up scores and excluding outliers with intersession differences of 4 points or more^21^ (*n* = 9), we calculated ICCs using a 2-way mixed-effects model for absolute agreement, single-measurement reliability (ICC[3,1]). The absolute agreement ICC was .74 (95% CI, .54 to .85) for QuickCog and .46 (95% CI, .16 to .67) for MoCA. Corresponding consistency ICCs were marginally higher (QuickCog: .77;

MoCA: .47), suggesting that practice effects predominantly affected absolute score reproducibility rather than rank-order stability. The elevated baseline MoCA scores in this high-functioning sample may have constrained between-subject variance (i.e., ceiling effects), potentially contributing to the lower ICC estimates for MoCA.

### 3.3 Content validity

The design of the QuickCog was guided by three core principles: (1) to cover the cognitive domains assessed by established MCI screening instruments; (2) to calibrate item difficulty to optimize sensitivity for pre-MCI detection; and (3) to maximize cross-cultural and cross-linguistic consistency in application. The instrument assesses nine cognitive domains: language, orientation, memory, calculation, attention, conceptual thinking, visuospatial ability, executive function, and processing speed.

Content validity was established through alignment with recognized neuropsychological frameworks.^12,22–25^ Detailed descriptions of the difficulty calibration strategies, graded recall paradigm, cross-cultural adaptation protocols, and processing speed metrics are provided in the Supplementary Appendix (**Supplementary Figures 1** and 2).

### 3.4 Concurrent validity

Given the multidomain design shared with the MoCA, concurrent validity was evaluated by examining the correlation between QuickCog and MoCA total scores. The unadjusted Spearman rank correlation was strong (*ρ* = .81; 95% CI, .78 to .83; *P* < .001; *n* = 602). To account for potential confounding by demographic and clinical factors, partial Spearman correlations were calculated within each of 100 multiply imputed datasets and pooled, adjusting for depressive symptoms (PHQ-9), educational attainment, age, sex, and study city. The association remained robust after adjustment (*ρ* = .62; 95% CI, .57 to .67; *P* < .001) (**Supplementary Figure 3**). These findings support the concurrent validity of the QuickCog relative to the MoCA. The persistence of a strong correlation following comprehensive covariate adjustment indicates that the association reflects shared underlying cognitive constructs rather than confounding by demographic or affective variables.

### 3.5 Construct Validity

Exploratory factor analysis of the 24 QuickCog items retained seven factors, accounting for 53.1% of cumulative variance. Eighteen items (75%) demonstrated factor loadings ≥.50, with only one item exhibiting mild cross-loading. Each factor was stably supported by at least three high-loading items, consistent with the simple structure principle. In contrast, applying the identical strategy to the MoCA retained seven factors explaining 50.6% of the variance, but only 12 items (50%) achieved loadings ≥.50. The MoCA exhibited more cross-loadings, and several factors were supported by fewer than three high-loading items, indicating a less clear simple structure and potentially limited factor stability compared with the QuickCog.^26^

### 3.6 Regression-Based Normative Data for QuickCog

Normative equations were derived using multiple linear regression in a reference sample of 342 individuals without mild cognitive impairment (education-adjusted MoCA ≥25; PHQ-9 <10). The final model retained age and years of education as significant linear predictors of QuickCog scores (*β*= −.080 and .191, respectively; both *P* < .001), whereas sex was not significant (*β*= .163, *P* = .58); the model explained 40.7% of the variance (adjusted *R*² = .401). Normative scores were calculated as standardized residuals from predicted values, with a threshold of −1.5 SD indicating potential cognitive impairment warranting further evaluation. Detailed model specifications, linearity assessments, sensitivity analyses, residual diagnostics, and the stepwise calculation algorithm are provided in the Supplementary Appendix, together with an Excel-based clinical calculator (**Supplementary File 1**).

### 3.7 Association of Demographic and Psychosocial Factors with QuickCog and MoCA Scores

In multivariable analyses using restricted cubic splines and multiple imputation (m = 100), both instruments showed a nonlinear positive association with education (plateau at 10–13 years) and a linear negative association with age; however, the age effect was approximately twofold stronger for the QuickCog (*β*= −.094) than for the MoCA (*β*= −.048; both *P* < .001) (**Figure 1**). Depressive symptoms (PHQ-9) and geographic variation were significantly associated with MoCA scores but not with QuickCog scores, indicating greater robustness of the QuickCog to mood and regional confounders. Across the full predictor range, the QuickCog scores were consistently lower than the MoCA scores by a median of 4.0 points (IQR, 2.0 to 5.0; rank-biserial *r* = .85), suggesting a systematic downward shift in absolute scoring. Detailed model specifications, nonlinearity tests, imputation diagnostics, and subgroup analyses are provided in the Supplementary Appendix (**Supplementary Tables 3–5**).

**Figure 1.**
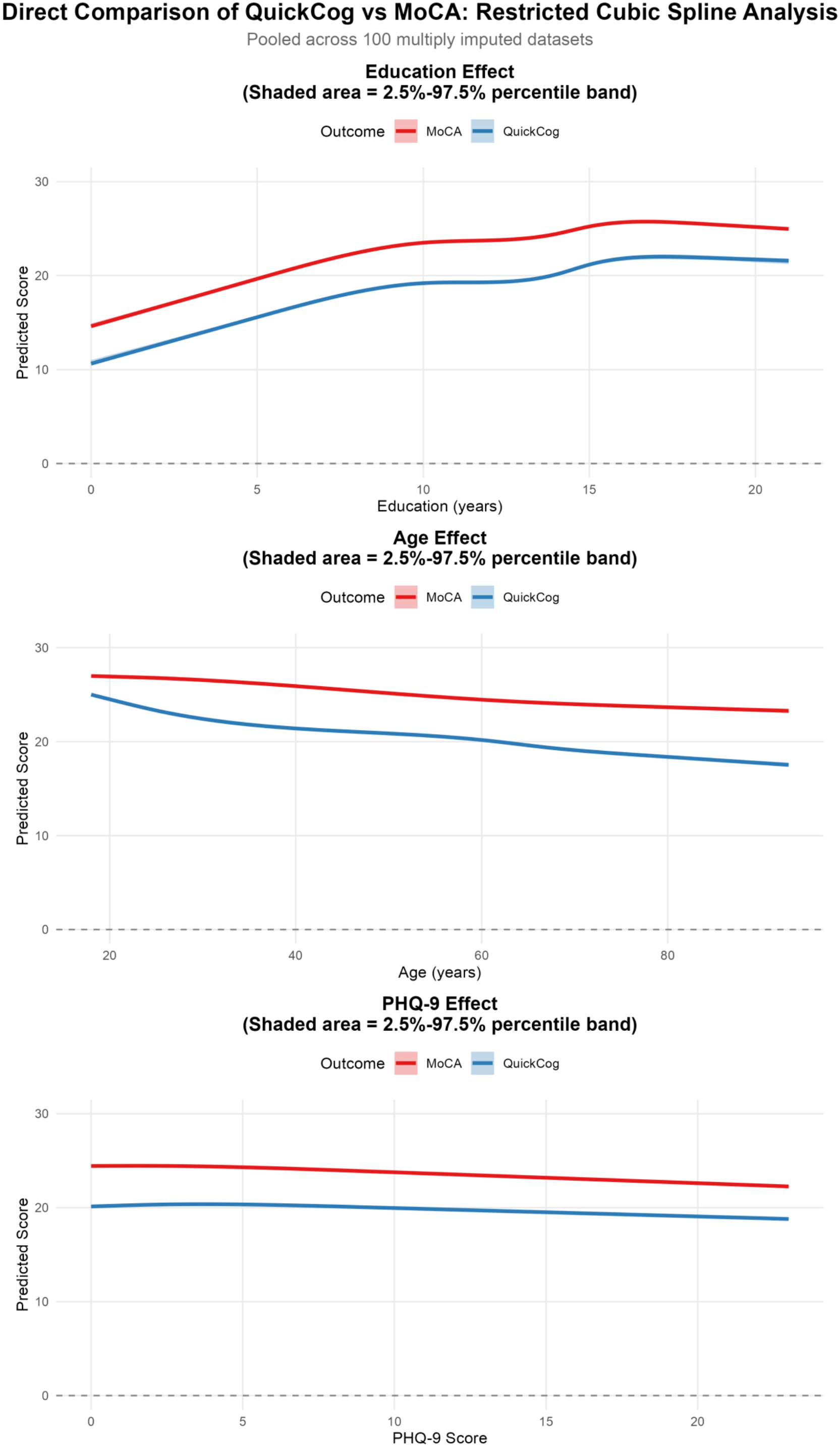
Comparison of Restricted Cubic Spline Curves for QuickCog and MoCA Across 3 Predictors. Each row compares MoCA and QuickCog across years of education (top), age (middle), and Patient Health Questionnaire-9 (PHQ-9) score (bottom). Solid lines represent pooled point estimates derived from 100 multiply imputed datasets combined using Rubin rules. Shaded regions indicate the 2.5th–97.5th percentile bands, reflecting within- and between-imputation variability. Both tests exhibit a nonlinear, S-shaped positive association with education and a strictly linear negative association with age. Notably, depressive symptoms (PHQ-9 score) are negatively associated with MoCA scores but not with QuickCog scores. Across all covariate ranges, predicted QuickCog scores are consistently lower than predicted MoCA scores, suggesting that the QuickCog imposes greater cognitive demands, thereby yielding lower scores.

### 3.8 Correlation between objective cognitive scores and subjective cognitive decline

Associations between objective cognitive scores (QuickCog total score, MoCA total score, and delayed word recall subscores for both instruments) and SCD-9 total scores were assessed using Spearman rank-order correlation coefficients (***ρ***). Partial Spearman correlations, adjusted for age, years of education, and depressive symptoms (PHQ-9 score), were computed to account for potential confounding. Missing values among the 602 participants were addressed via multiple imputation by chained equations with predictive mean matching (m = 100). The imputation model incorporated all analysis variables and covariates to satisfy the congeniality assumption. Correlation coefficients from each imputed dataset were Fisher *z* transformed, pooled using Rubin rules, and back-transformed to report pooled ***ρ*** estimates with 95% CIs. ***P*** values were adjusted for multiple comparisons using the Bonferroni method.

In bivariate analyses, all four objective cognitive metrics exhibited significant inverse correlations with SCD-9 scores (*ρ* range, −.32 to −.27; all *P* < .001), indicating that poorer objective cognitive performance was associated with greater subjective memory complaints. However, after adjustment for age, years of education, and depressive symptoms, only the partial correlation between the QuickCog total score and the SCD-9 score remained statistically significant before multiplicity adjustment (***ρ* =** −.10; unadjusted *P* = .013; Bonferroni-adjusted *P* = .104). Associations for the remaining three metrics were attenuated to null, with 95% CIs spanning zero (**Table 3**).

**Table 3.** Spearman and Partial Correlations Between Objective Cognitive Scores and SCD-9 (N=602)

| Analysis | Variable | *ρ* | 95% CI | *P* Value | Adjusted *P* Value |
|---|---|---|---|---|---|
| Bivariate | QuickCog total score | −.32 | −.39 to −.24 | <.001 | <.001 |
|  | 7-word delayed recall (QuickCog) | −.27 | −.34 to −.19 | <.001 | <.001 |
|  | MoCA total score | −.31 | −.38 to −.23 | <.001 | <.001 |
|  | 5-word delayed recall (MoCA) | −.29 | −.36 to −.21 | <.001 | <.001 |
| Partial<sup>‡</sup> | QuickCog total score | −.10 | −.18 to −.02 | .013 | .104 |
|  | 7-word delayed recall (QuickCog) | .02 | −.06 to .10 | .622 | >.999 |
|  | MoCA total score | −.02 | −.10 to .06 | .656 | >.999 |
|  | 5-word delayed recall (MoCA) | −.05 | −.13 to .03 | .257 | >.999 |

Abbreviations: MoCA, Montreal Cognitive Assessment; PHQ-9, Patient Health Questionnaire-9; SCD-9, Subjective Cognitive Decline questionnaire.
<sup>‡</sup> Adjusted for age, years of education, and PHQ-9 scores. Values represent pooled estimates across *m* = 100 multiply imputed datasets using Rubin rules. Adjusted *P* values were Bonferroni corrected for multiple comparisons (8 tests: 4 bivariate and 4 partial correlations).

## 4. Discussion

This study establishes the psychometric robustness of the QuickCog as a brief, objective cognitive screening instrument for the pre-MCI stage and demonstrates a marked discordance between objective cognitive performance and SCD. The QuickCog exhibited internal consistency and construct validity comparable to the MoCA, with strong concurrent validity. Unlike conventional screeners optimized for MCI or mild dementia, the QuickCog appears better calibrated for the subtler cognitive variation’s characteristic of earlier disease stages. Its performance showed relative insensitivity to geographic variation and depressive symptomatology, factors that frequently confound self-report measures and some brief cognitive tests. This enhanced robustness may facilitate more standardized cross-regional comparisons and reduce false-positive referrals driven by mood or cultural biases. Furthermore, its calibrated item difficulty profile may improve discriminative validity in high-functioning or minimally impaired populations.

Our data reveal consistently weak correlations between SCD-9 ratings and QuickCog/MoCA total and delayed recall scores, indicating that objective performance and subjective concerns assess largely independent clinical constructs. These results highlight that SCD and objective screening reflect divergent clinical dimensions with limited concordance. Subjective complaints poorly mirror objective cognitive status, and conversely, brief objective cognitive screening scores are inadequate indicators of the severity of self-reported cognitive decline. This nonparallel relationship reinforces the necessity of integrating objective cognitive testing into pre-MCI evaluation frameworks, particularly when SCD is used as a standalone screening criterion.

Pathological changes associated with AD occur 40–50 years prior to the onset of typical symptoms,^27–29^ suggesting that mild AD-related brain pathology changes, accompanied by cognitive alterations, may begin in young adults around 20 years of age.^30^ During the MCI or pre-MCI period, AD-related brain pathology may go through an accelerated deterioration phase.^7–9^ The pre-MCI phase represents a critical window for disease-modifying interventions. As neurodegenerative burden progresses and crosses a functional threshold, therapeutic efficacy typically declines, ^3^ underscoring the urgency of accurate early identification.^31^ The historical absence of validated, objective screening tools tailored to pre-MCI has hindered timely enrollment in prevention trials and routine clinical monitoring. By addressing this gap, the QuickCog offers a reliable, scalable instrument for early detection.

Despite the eligibility requirement of self- or informant-reported independence in ADLs, a subset of participants exhibited MoCA scores typically indicative of dementia. This finding aligns with a previous study reporting mean MoCA scores of approximately 26 in non-MCI individuals, 21 in those with MCI, and 16 in patients with dementia,^32^ and is consistent with prior evidence that individuals with mild dementia may live independently in familiar settings.^33^ Consequently, the resulting cognitive heterogeneity within our cohort enhances the robustness of the psychometric evaluation across a broader clinical spectrum.

This study has several limitations. First, normative data were derived from a non-MCI cohort defined by MoCA cutoff scores, which does not exclude individuals with pre-MCI. Establishing norms from a population entirely free of pre-MCI is methodologically challenging. Moreover, within the framework of Alzheimer disease cognitive staging, normative scores should serve as reference benchmarks rather than definitive diagnostic thresholds; longitudinal assessment of cognitive decline relative to baseline is therefore more clinically informative.^5^ Additionally, during the pre-MCI stage, some individuals may exhibit elevated cognitive performance due to neural hyperactivity or hypermetabolism (potentially responses to early neurotoxic stimuli).^34^ Consequently, scores within or above the normative range do not preclude underlying neuropathology. Given these factors, the QuickCog is better suited for longitudinal monitoring of cognitive trajectories than for cross-sectional identification of impairment based solely on low single-test scores. Second, test-retest reliability analyses indicate that younger, highly educated participants may show slight score improvements upon short-term retesting, reflecting practice effects. Mitigation strategies should therefore be employed when serial testing is planned for this demographic.

## 5. Conclusions

In conclusion, the QuickCog demonstrates robust psychometric properties and provides a reliable, objective screening instrument specifically calibrated for the subtle cognitive deficit’s characteristic of the pre-MCI stage. The consistent discordance between objective performance and subjective cognitive decline confirms that these measures assess distinct clinical constructs, indicating that self-report alone is insufficient for early cognitive detection. By addressing a critical gap in preclinical assessment, the QuickCog supports the routine integration of objective testing alongside subjective evaluations to optimize early identification and guide timely intervention.

## Data Availability

All data produced in the present study are available upon reasonable request to the authors.

