## Supplementary Appendix for "Uncoupling of Subjective Complaints and Objective Performance: Multicenter Validation of the QuickCog Scale as a Robust Pre-MCI Screening Tool"

### Supplementary Methods

#### Data Analysis

Results are presented as point estimates with 95% confidence intervals (CIs). Internal consistency was evaluated using Cronbach *α*. Associations between continuous variables were examined using Spearman rank correlation coefficient (*ρ*), whereas associations between categorical variables were assessed using *χ*² tests or Fisher exact tests, as appropriate.

Test–retest reliability was assessed using a 2-way mixed-effects model for absolute agreement, single measurement, reported as the intraclass correlation coefficient (ICC[3,1]), as the same examiner administered the instrument on 2 occasions. This approach evaluates both rank-order stability and absolute score consistency. ICC estimates with 95% CIs were interpreted according to established thresholds: <.50 (poor), .50–.74 (moderate), .75–.89 (good), and ≥.90 (excellent).^1^

Potential nonlinear associations between age, educational attainment, and cognitive scores were examined using multivariable linear regression models incorporating restricted cubic splines with 5 knots. The statistical significance of nonlinearity was evaluated using likelihood ratio–based tests assessing the joint significance of the nonlinear spline terms.

Missing data were assumed to be missing at random. Multiple imputation by chained equations (MICE) was used to handle missing values, with continuous variables imputed using predictive mean matching. We generated 100 imputed datasets, with 100 iterations between imputations to ensure convergence. Each dataset was analyzed separately, and results were pooled using Rubin rules.

Analyses utilized R (version 4.5.2): dplyr (data manipulation), mice (multiple imputation), miceadds (D_3_ test for multiply imputed data), psych (factor analysis for construct validity; Cronbach α estimation), rms (restricted cubic spline regression), and ggplot2 (visualization). A 2-sided *P* < .05 was considered statistically significant.

### Supplementary Results

#### Content validity

To mitigate ceiling effects commonly observed in high-functioning or pre-MCI populations, the QuickCog ^2^ (www.quickcog.com) incorporates strategically elevated difficulty thresholds and stricter scoring criteria. For instance, the semantic fluency cutoff is set at ≥17 words, a threshold derived from normative data across 15 languages,^3^ and the cube copying task requires a geometrically accurate cube with nearly equal edge lengths, whereas the Montreal Cognitive Assessment (MoCA) accepts approximations of rectangular prisms. In the calculation subtest, four operations (addition, subtraction, multiplication, division) were sequenced by increasing complexity. Accuracy rates demonstrated the expected difficulty progression (addition: 99% [8%]; subtraction: 97% [17%]; multiplication: 89% [31%]; division: 81% [40%]; mean [SD]). Given nonnormal distributions, a Friedman test confirmed significant differences in performance ranks (*χ²₃* = 212.32, ***P*** < .001), with Bonferroni-corrected post hoc Wilcoxon signed-rank tests validating all pairwise comparisons (all adjusted ***P*** < .012). To further prevent ceiling effects, the difficulty of the forward and backward digit span tasks was increased. Conversely, to mitigate floor effects, foundational items such as naming common objects were incorporated to ensure accessibility for individuals with lower baseline cognitive function.

The word recall task incorporates a graded-difficulty design to simultaneously mitigate ceiling and floor effects. During the encoding phase (immediate recall), items are presented with differential exposure frequencies: the first three words are presented three times, the two middle words twice, and the final two words only once. This manipulation creates a stepped difficulty gradient for delayed recall, wherein singly presented items are anticipated to be the most challenging to retrieve, while triply presented items are expected to be the most readily recalled (Supplementary Figure 1).

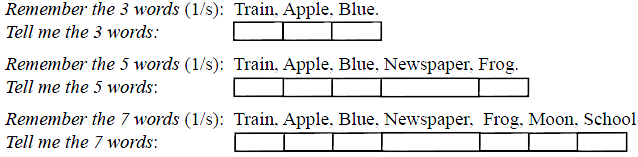

Supplementary Figure 1. Graded Word Recall Task Design

Visuospatial dysfunction, including getting lost in familiar settings or during driving, is a recognized manifestation of cognitive impairment in individuals with Alzheimer disease.^4-6^ Therefore, a maze test is included in the QuickCog to evaluate the capacity for spatial navigation, planning, and foresight (Supplementary Figure 2). The correct path passes through the center, the 4 corners, and both halves of each edge of the square. Dead ends of various lengths are embedded along the correct path; avoiding longer dead ends requires greater capacity for planning and foresight.

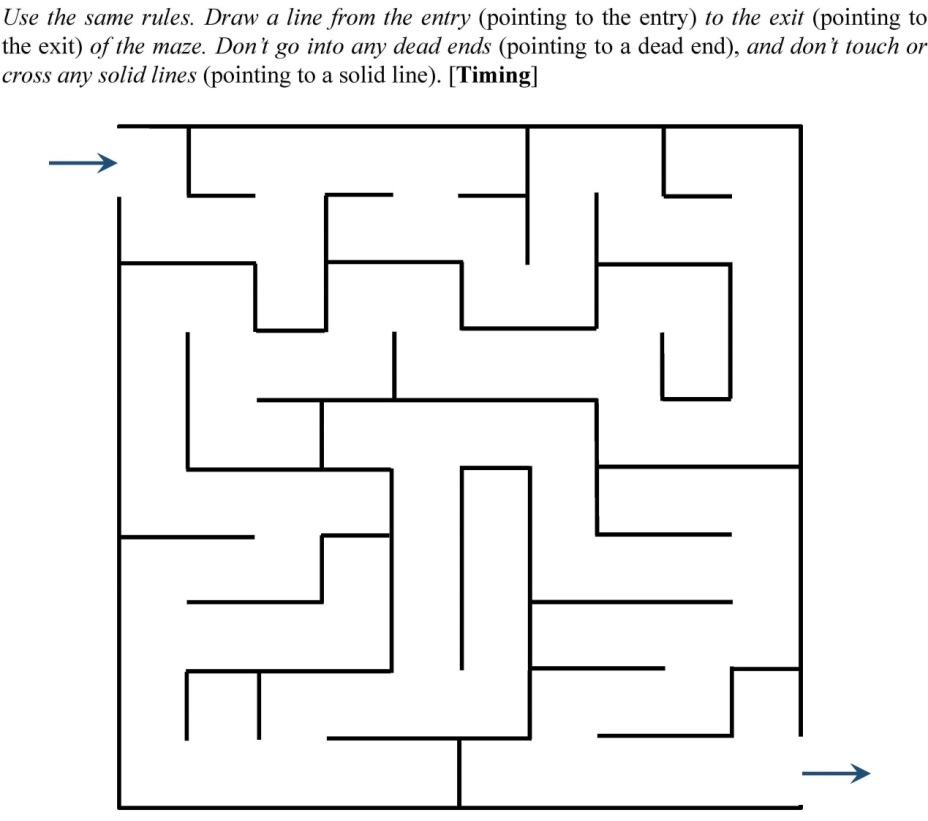

Supplementary Figure 2. Maze Task in the QuickCog

Additionally, *gray box* items are included (e.g., 9-3-7 for Digits Backward). Although these items do not contribute to the total score, they provide supplementary data to help identify and differentiate cognitive changes in individuals with lower cognitive performance. Similarly, the graded-difficulty design of the word recall task features a hierarchical structure, allowing the immediate recall section to detect subtle deficits in participants with lower baseline cognitive abilities.

Cross-cultural and linguistic equivalence was prioritized. The instrument uses universally familiar vocabulary and commonly encountered objects to minimize bias, ensuring that content does not rely on specialized knowledge associated with high socioeconomic status, advanced education, or specific cultural contexts. This design directly addresses lexical frequency biases inherent in tools such as the Boston Naming Test, which stratifies items according to English-specific word frequency, progressing from high-frequency terms (e.g., *bed*) to low-frequency ones (e.g., *abacus*). However, normative word frequency varies substantially across regions and cultures. For example, while the term *abacus* is considered low-frequency in the United Kingdom and the United States, it remains a highly familiar concept in East Asian countries such as China, Japan, and South Korea. The QuickCog also explicitly excludes culturally bound idioms (e.g., "A stitch in time saves nine") and proverbs that lack direct cross-linguistic equivalents (e.g., "No ifs, ands, or buts"). Furthermore, to ensure cross-linguistic comparability, the instrument employs category fluency rather than letter fluency, as the latter is inapplicable to nonalphabetic languages.

Finally, the QuickCog places specific emphasis on processing speed. Standardized administration pacing is required to capture initial responses and establish comparable baselines across participants. Response times are systematically recorded for several subtests, including animal fluency, cube copying, clock drawing, and maze navigation. By incorporating processing speed metrics, the instrument enhances sensitivity for detecting subtle longitudinal cognitive changes.

#### Concurrent validity

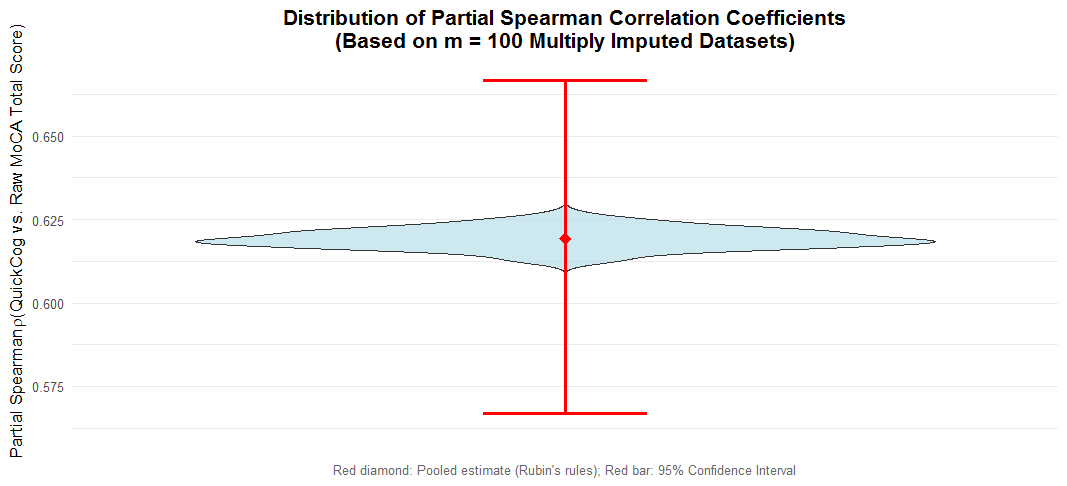

Supplementary Figure 3. Distribution of Partial Spearman Correlation Coefficients Between QuickCog and Raw MoCA Total Scores Across 100 Multiply Imputed Datasets

The light blue violin plot depicts the kernel density of correlation estimates from each imputed dataset. The red diamond indicates the pooled point estimate (*ρ* = .62) derived using Rubin's rules, and the red error bar represents the 95% CI, .57 to .67. The narrow, symmetric distribution indicates high stability of the concurrent validity estimate after adjustment for age, educational attainment, depressive symptoms (PHQ-9), sex, and study city.

#### Construct Validity

Exploratory factor analysis of the 24 QuickCog items was conducted using principal component analysis (PCA) as the extraction method, followed by varimax orthogonal rotation (*n* = 602). The Kaiser–Meyer–Olkin (KMO) measure of sampling adequacy was .84, and Bartlett test of sphericity was significant (*χ²*(276) = 2724.08, *P* < .001), supporting the suitability of the data for factor extraction. Seven factors were retained based on the eigenvalue greater than 1 criterion (Kaiser criterion), accounting for a cumulative variance of 53.1% after rotation. Item communalities ranged from .21 to .85, with the "Large Maze" (.21) and "Cube" (.32) items showing notably low values. Eighteen items (75%) demonstrated factor loadings of .50 or higher, and only the "Division" item exhibited mild cross-loading (primary loading = .51, secondary loading = .44, difference = .08). Each factor was stably supported by at least 3 items with loadings of .50 or higher, consistent with the simple structure principle in factor analysis.^8^

Applying the identical analytic strategy to the 24 MoCA items, the KMO value was .79, and Bartlett test was significant (*χ²*(276) = 2168.52, *P* < .001). Seven factors were retained, explaining a cumulative variance of 50.6% after rotation. Item communalities ranged from .20 to .69, with the "Date" item showing markedly low communality (.20). Only 12 items (50%) achieved factor loadings of .50 or higher, 7 items loaded below .50, and two items ("Rhino" naming and "Delayed Recall") exhibited cross-loadings (primary–secondary loading difference < .20). Several factors were supported by only two high-loading items, falling slightly below the recommended minimum of at least three items per factor for stable interpretation under the simple structure framework, suggesting potentially limited factor stability.

The core similarities between the 2 instruments lie in their factor structures: both yielded seven factors with comparable cumulative variance explained (50.6%–53.1%), and the majority of items demonstrated communalities greater than .40, indicating moderate to substantial explanatory power of the extracted factors for item variance.

Key differences emerged in factor structure clarity: QuickCog showed a higher proportion of high-loading items (75% vs 50%), fewer cross-loading items (one mild case vs two), and more consistent factor support (all factors supported by at least three high-loading items). In contrast, MoCA exhibited a greater number of moderate-loading items (.40–.50) and instances of factors supported by fewer than three high-loading items.

Collectively, these results suggest that, in the present sample, the QuickCog factor loading matrix more closely approximates the simple structure principle, with modestly clearer item–factor associations relative to the MoCA.

#### Regression-Based Normative Data for QuickCog

**Reference sample derivation and characteristics**

Participants with education-adjusted MoCA scores of 25 or higher were initially included; those with PHQ-9 scores of 10 or higher were subsequently excluded, yielding a final sample of 342 individuals used to establish QuickCog normative data. Consequently, similar to published MoCA norms, these norms apply to individuals without mild cognitive impairment rather than to a stricter pre-MCI-free cohort.

**Model Specification and Predictor Selection**

Normative equations were derived using multiple linear regression, with QuickCog total score as the dependent variable and age, years of education, and sex as candidate predictors. Continuous predictors (age, education) were mean-centered prior to analysis to reduce multicollinearity and enhance interpretability of the intercept term. Sex was dummy coded (0 = male, 1 = female).

1-way analysis of variance revealed no significant differences in QuickCog performance across study cities (*F*(3, 338) = 1.78, *P* = .15; partial *η*² = .016, based on type III sums of squares). Consequently, study city was excluded from the final normative model.

**Assessment of Linearity Assumptions**
To evaluate potential nonlinear associations between continuous predictors and cognitive performance, we fitted restricted cubic spline models with 3 knots placed at the 10th, 50th, and 95th percentiles and compared their fit to multiple linear regression models using likelihood ratio tests. Neither age (nonlinear *χ² = .01, P = .94**) nor education (nonlinear *χ² = 1.34, P = .25*) exhibited statistically significant nonlinear effects. The nested model comparison further confirmed that restricted cubic spline models did not significantly improve fit over linear specifications (*F* = .79, *P* = .46). Accordingly, linear terms were retained for all predictors.

**Evaluation of Sampling Weighting**
We explored inverse probability weighting to correct for potential bias in age distribution. However, weighted models exhibited heteroscedastic residuals (Breusch-Pagan test, *P* < .05), unexpected nonlinear age effects inconsistent with theoretical expectations, and no improvement in fit upon inclusion of polynomial or interaction terms. Thus, unweighted results were reported.

**Hierarchical Model Comparison**
To assess incremental predictive utility, we conducted hierarchical regression analyses. Step 1 entered linear main effects (age, education, sex); Steps 2–3 sequentially added quadratic and cubic terms for age and education; Step 4 introduced all 2-way interactions. The main-effects model significantly predicted QuickCog scores (*R*² = .407, adjusted *R*² = .401; *F*(3, 338) = 77.22, *P* < .001). Subsequent addition of quadratic terms (Δ*R*² = .004, *P* = .343), cubic terms (Δ*R*² < .001, *P* = .890), and interactions (Δ*R*² = .011, *P* = .102) did not yield statistically significant improvements in model fit. Thus, the linear main-effects specification was retained for normative derivation.

**Final Model Results**

Parameter estimates for the final multiple linear regression model are presented in Supplementary Table 1. Both age (*β* = −.080, *P* < .001) and education (*β* = .191, *P* < .001) were significant predictors, whereas sex was not (*β* = .163, *P* = .58)

Supplementary Table 1. Linear Regression Model Parameters for QuickCog Normative Equations (*n* = 342)

| Variables | Regression coefficient | Standard Error | 95% CI | *t* | *P* | Tolerance | VIF |
| --- | --- | --- | --- | --- | --- | --- | --- |
| Intercept | 23.316 | 0.225 | 22.874 to 23.758 | 103.678 | <.001 | — | — |
| Age | −.080 | .008 | −.096 to −.065 | -10.111 | <.001 | .693 | 1.443 |
| Education | .191 | .048 | .096 to .286 | 3.946 | <.001 | .698 | 1.433 |
| Sexᵃ | .163 | .293 | −.414 to .740 | .556 | .579 | .986 | 1.015 |

Abbreviations: CI, confidence interval; SE, standard error; VIF, variance inflation factor.

ᵃ Sex was dummy coded (0 = male, 1 = female). Age and years of education were mean centered by subtracting the sample mean from each participant's raw value. Both age and education significantly predicted QuickCog scores, whereas sex was not a significant predictor (*B* = .163, *t* = .556, *P* = .579). All predictors demonstrated acceptable multicollinearity (VIF < 5). Tolerance = 1/VIF. Thresholds: VIF < 5 and Tolerance > .10 indicate no substantial multicollinearity.^7^

**Model Assumption Verification**

Linear regression assumptions were assessed using standard diagnostic procedures. Multicollinearity was negligible, with variance inflation factors ranging from 1.02 to 1.44 and tolerance values from .69 to .99, all well within acceptable limits (VIF < 5; Supplementary Table 1). Residuals exhibited approximate normality (skewness = −0.36, kurtosis = 0.26) and homoscedasticity (Breusch–Pagan test, *P* = .186), as confirmed by visual inspection of the quantile–quantile plot. No multivariate outliers or influential observations were detected: Mahalanobis distances remained below the critical threshold [*χ²*(3) > 16.27, *P* < .001; maximum = 13.34], and Cook distances were uniformly low (maximum = 0.068), well below conventional thresholds for concern. Complete residual diagnostics are summarized in Supplementary Table 2.

Supplementary Table 2. Residual Diagnostics for the Final Multiple Linear Regression Model Predicting QuickCog Scores (*n* = 342)

| Diagnostic statistic | Minimum | Maximum | Mean | SD |
| --- | --- | --- | --- | --- |
| Residual | -10.243 | 6.819 | 0 | 2.638 |
| Mahalanobis Distance | 0.744 | 13.339 | 2.991 | 1.720 |
| Cook Distance | <.001 | 0.068 | 0.003 | 0.006 |

Abbreviation: SD, standard deviation.

Values are based on unstandardized residuals from the final model (*R²* = .407, adjusted *R²* = .401). Mahalanobis distance critical threshold for multivariate outliers: *χ²*(3) > 16.27, *P* < .001. Cook distance threshold for influential observations: >1.0. All values remained within acceptable limits, indicating no substantial violations of regression assumptions.

**Normative Score Calculation**
Normative scores were derived using a 4-step regression-based framework.^9^

1. **Expected score prediction**: Calculate the predicted QuickCog score for an individual based on the individual's demographic characteristics:

*Ŷ*ᵢ = *β*₀ + *β*₁ × *Age*ᵢ + *β*₂ × *Sex*ᵢ + *β*₃ × *Education*ᵢ

2. **Residual derivation**: Compute the difference between the observed score (*Y*ᵢ) and the predicted score (*Ŷ*ᵢ):

*ê*ᵢ = *Y*ᵢ − *Ŷ*ᵢ

3. **Standardization:** Convert the residual to a standardized *z* score using the model's residual standard deviation (SDₑ):

*z*ᵢ = *ê*ᵢ / SDₑ

4. **Clinical interpretation**: Scores of −1.5 SDₑ or lower (6.7th percentile) indicate potential cognitive impairment warranting further evaluation.

A Microsoft Excel-based calculator implementing this algorithm is provided to facilitate clinical application (Supplementary File 1).

#### Association of Demographic and Psychosocial Factors with QuickCog and MoCA Scores

To evaluate the effects of five predictors—age, sex, study city, PHQ-9 score, and years of education—on QuickCog scores, we employed restricted cubic splines within a multivariable linear regression framework. To address missing values for years of education while ensuring compatibility between the imputation and analysis models, we generated 100 imputed datasets using multiple imputation by chained equations (MICE) with predictive mean matching. The imputation model incorporated the five predictors alongside QuickCog and MoCA scores. For continuous variables (age, years of education, and PHQ-9 score), spline basis functions were constructed with **5** knots placed at the 5th, 27.5th, 50th, 72.5th, and 95th percentiles; categorical variables (sex and study city) were included as dummy variables. Regression models were fitted independently across all 100 imputed datasets, and pooled estimates of regression coefficients, standard errors, and 95% confidence intervals were derived in accordance with Rubin rules.

To assess overall nonlinear associations between continuous predictors and cognitive scores, we performed multiparameter joint tests using the Rubin *D*_3_ statistic. Within each imputed dataset, we compared the full model incorporating restricted cubic spline terms against a reduced model containing only linear terms. Nested-model ***F*** statistics were computed and subsequently pooled across imputations according to Rubin rules to derive combined ***F*** values, degrees of freedom, and pooled ***P*** values for the overall test of nonlinearity. Additionally, we decomposed the contributions of linear versus nonlinear effects for each continuous variable using the Anova function from the rms package.

The same analytical approach was applied to evaluate associations of the five predictors with raw MoCA scores.

We assessed the robustness of the multiple imputation procedure using three diagnostic metrics: (1) the fraction of missing information (FMI), representing the proportion of total variance attributable to missingness; (2) between- and within-imputation variances, quantifying variability across imputations and sampling error, respectively; and (3) relative efficiency (RE = 1 / [1 + λ/*m*]), evaluating whether the number of imputations adequately preserved estimation precision.

FMI values for all variables remained below the conventional threshold of .05, ranging from .0017 to .0410 (median, .0155) in the QuickCog model and from .0031 to .0179 (median, .0079) in the MoCA model, indicating that missingness introduced negligible additional uncertainty into the parameter estimates. The maximum between-imputation standard deviation was .037 (for the Kunming study city variable in the QuickCog model), substantially lower than the corresponding within-imputation standard error (.427); the resulting ratio (<9%) indicates high stability of estimates across imputations. Relative efficiency reached 100% for all variables, confirming that 100 imputations were sufficient to preserve statistical precision (Supplementary Table 3). Collectively, these diagnostics confirm that the imputation procedure was well-calibrated and that subsequent pooled inferences derived via Rubin rules are highly robust.

Supplementary Table 3. Robustness of Multiple Imputation Estimates

| Variable | Pooled Estimateᵃ | Between-Imputation SDᵇ | Within-Imputation SEᶜ | Relative Efficiencyᵈ |
| --- | --- | --- | --- | --- |
| **QuickCog (*n* = 602)** | | |  |  |
| Sex (female) | −0.116 | 0.016 | 0.287 | 100% |
| City: Nanjing | 0.603 | 0.036 | 0.411 | 100% |
| City: Kunming | 0.611 | 0.037 | 0.427 | 100% |
| City: Changsha | −0.719 | 0.031 | 0.410 | 100% |
| PHQ-9 | −0.047 | 0.002 | 0.042 | 100% |
| Age | −0.094 | 0.001 | 0.008 | 100% |
| Education | 0.489 | 0.009 | 0.042 | 100% |
| **MoCA (*n* = 602)** | |  |  |  |
| Sex (female) | −0.071 | 0.016 | 0.247 | 100% |
| City: Nanjing | 1.001 | 0.028 | 0.354 | 100% |
| City: Kunming | 0.739 | 0.024 | 0.368 | 100% |
| City: Changsha | −0.817 | 0.028 | 0.353 | 100% |
| PHQ-9 | −0.092 | 0.002 | 0.036 | 100% |
| Age | −0.048 | 0.001 | 0.007 | 100% |
| Education | 0.491 | 0.005 | 0.036 | 100% |

Abbreviations: FMI, fraction of missing information; SD, standard deviation; SE, standard error.

ᵃ Pooled estimate indicates the pooled regression coefficient, referring to the final estimate of the regression parameter obtained by combining results from 100 multiply imputed datasets in accordance with Rubin rules.

ᵇ Between-imputation SD indicates the square root of the between-imputation variance (*B*).

ᶜ Within-imputation SE indicates the square root of the average within-imputation variance (*Ū*).

ᵈ Relative efficiency was calculated as 1 / [1 + λ/m], where λ is the FMI and *m* is the number of imputations (*m* = 100).

All FMI values were <.05, indicating minimal information loss due to missing data. Between/Within variance ratios ranged from 0.2% (PHQ-9) to 8.7% (City: Kunming), all <10%, confirming that imputation-induced uncertainty was minimal relative to sampling error.

Results were highly consistent across both cognitive instruments (Figure 1; Supplementary Table 4). First, overall tests for nonlinearity were statistically significant in all 100 imputed datasets for both models (QuickCog: Rubin D₃ *P*=.0003; MoCA: *P*<.0001), supporting the use of restricted cubic splines for modeling continuous predictors. Second, the nonlinear positive association between years of education and cognitive scores was robust across both outcomes (significant in 100 of100 imputations; QuickCog: median *P* = 6.73×10⁻⁵; MoCA: median *P* = 7.36×10⁻⁸), with both curves exhibiting an S-shaped trajectory and a plateau phase between 10 and 13 years of education. Third, the linear negative association with age strictly adhered to linearity assumptions in both models (nonlinearity *P* ≥ .05 in 0 of100 imputations; QuickCog: *β* = −0.094, 95% CI −0.110 to −0.078; MoCA: *β* = −0.048 [95% CI, −0.062 to −0.034]; both *P* < 0.001) (Supplementary Table 5).

Supplementary Table 4. Association of Demographic and Psychosocial Factors with QuickCog and MoCA Scores (*N* = 602)

| Variable | QuickCog Score, | | MoCA Score, | |
| --- | --- | --- | --- | --- |
|  | *β* (95% CI) | *P* Value | *β* (95% CI) | *P* Value |
| Age, per y | −0.094 (−0.110 to −0.078) | < .001 | −0.048 (−0.062 to −0.034) | < 0.001 |
| Education, per yᵃ | 0.489 (0.405 to 0.572) | < .001 | 0.491 (0.420 to 0.562) | < 0.001 |
| PHQ-9 score | −0.047 (−0.167 to 0.074) | .336 | −0.092 (−0.166 to −0.018) | .017 |
| Sex |  |  |  |  |
| Male | 0 [Reference] |  | 0 [Reference] |  |
| Female | −0.116 (−0.738 to 0.507) | .694 | −0.069 (−0.560 to 0.422) | .781 |
| City |  |  |  |  |
| Beijing | 0 [Reference] |  | 0 [Reference] |  |
| Nanjing | 0.603 (−0.220 to 1.425) | .148 | 1.000 (0.299 to 1.702) | .005 |
| Kunming | 0.611 (−0.246 to 1.467) | .159 | 0.737 (0.004 to 1.469) | .049 |
| Changsha | −0.719 (−1.557 to 0.119) | .090 | −0.827 (−1.528 to −0.127) | .021 |

Abbreviation: CI, confidence interval.

ᵃ Education was modeled with restricted cubic splines due to significant nonlinearity; the linear coefficient represents the summary linear estimate (average marginal effect) across the observed range. All 5 variables (age, education, PHQ-9 score, sex, and city) were simultaneously included in each multivariable linear regression model; coefficients represent the association of each variable with cognitive score after adjustment for the remaining 4. Estimates are pooled regression coefficients from models with restricted cubic splines for education (knots at the 5th, 27.5th, 50th, 72.5th, and 95th percentiles) and linear terms for age and PHQ-9 score. Estimates were combined from 100 multiply imputed datasets using Rubin rules.

Supplementary Table 5. Tests for Nonlinear Associations Using Restricted Cubic Splines (*N*=602)

| Variable | QuickCog Score | | | MoCA Score | | |
| --- | --- | --- | --- | --- | --- | --- |
|  | Significant Count^a^ | Median *P* Valueᵇ | Pooled *P* Valueᶜ | Significant Count^a^ | Median *P* Valueᵇ | Pooled *P* Valueᶜ |
| Overall model | — | — | .0003 | — | — | < .0001 |
| Age | 0 | .512 | — | 0 | .878 | — |
| Education | 100 | 6.73×10⁻^5^ | — | 100 | 7.36×10⁻^8^ | — |
| PHQ-9 score | 0 | .344 | — | 0 | .412 | — |

Abbreviation: MoCA, Montreal Cognitive Assessment.
ᵃ Datasets (out of 100) with *P* < .05 for the variable-specific nonlinear test.
ᵇ Median of 100 dataset-specific *P* values.
ᶜ Joint test of all continuous variables using the Rubin D_3_ method; pooled *P* values are shown (QuickCog: *F*(7, 1174) = 3.985; MoCA: *F*(7, 1174) = 5.714).

Notable differences emerged between the 2 instruments. Depressive symptoms (PHQ-9 score) showed a significant linear negative association with MoCA scores (*β* = −0.092; 95% CI, −0.166 to −0.018; *P* = .017) but no significant association with QuickCog scores (*β* = −0.047; 95% CI, −0.167 to 0.074; *P* = .336). Geographic differences were evident for the MoCA: scores varied significantly by study city relative to the reference city (Nanjing: *β* = 1.000, *P* = .005; Changsha: *β* = −0.827, *P* = .021), corresponding to an absolute difference of 1.83 points. In contrast, city-level differences for the QuickCog did not reach statistical significance (Nanjing: *β* = 0.603, *P* = .148; Changsha: *β* = −0.719, *P* = .090; absolute difference, 1.32 points). Finally, the magnitude of the age effect was approximately twofold greater for the QuickCog than for the MoCA (*β* = −0.094 vs −0.048), suggesting that the QuickCog may be more sensitive to age-related cognitive decline.

Lower predicted scores were observed for the QuickCog relative to the MoCA across the full range of education, age, and PHQ-9 scores, suggesting a consistent downward shift in absolute scoring (Figure 1). In line with this, MoCA scores were significantly higher than QuickCog scores [median (IQR), 25 (22–28) vs 21 (17–25)]. The median of paired differences (MoCA − QuickCog) was 4 (IQR, 2 to 5), with a Hodges–Lehmann estimate of location shift of −4 (95% CI, −4 to −4; Wilcoxon signed-rank test with continuity correction: *V* = 2145.5; *Z* = 20.76; *P* < .0001). The narrow confidence interval reflects the high consistency of paired differences across the large sample (*n* = 602), where 53% of participants showed differences of 2–5 points and the modal difference was 4 points (13.8%). The effect size was large (rank-biserial correlation *r* = .85).

Relative to the MoCA, the QuickCog appears to more closely approximate pure cognitive ability, demonstrating greater robustness to both geographic variation (as evidenced by the absence of significant city-level differences) and depressive symptomatology.
