## Supplementary figures and images for "Uncoupling of Subjective Complaints and Objective Performance: Multicenter Validation of the QuickCog Scale as a Robust Pre-MCI Screening Tool"

### Supplementary Appendix

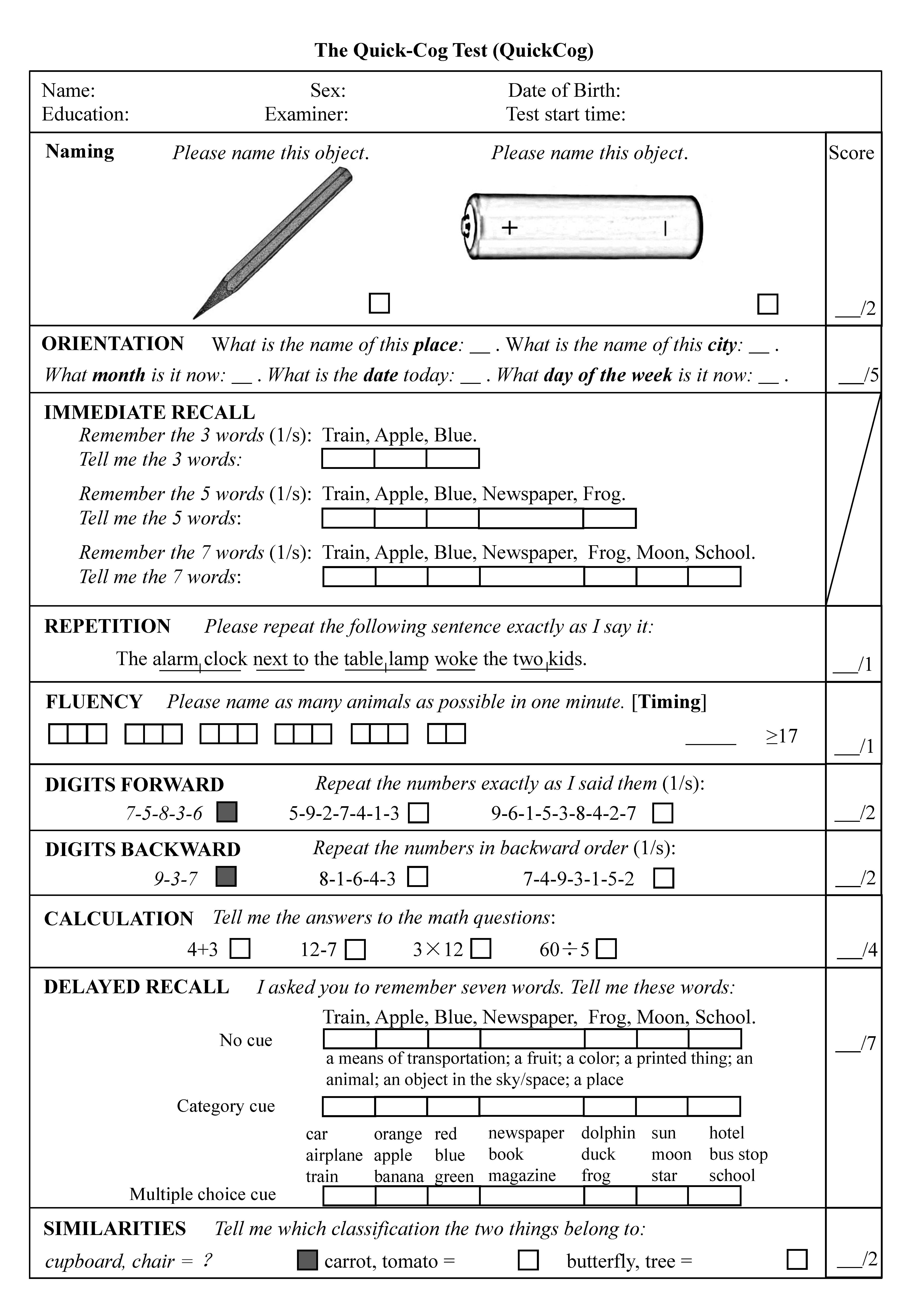

### Supplementary Appendix

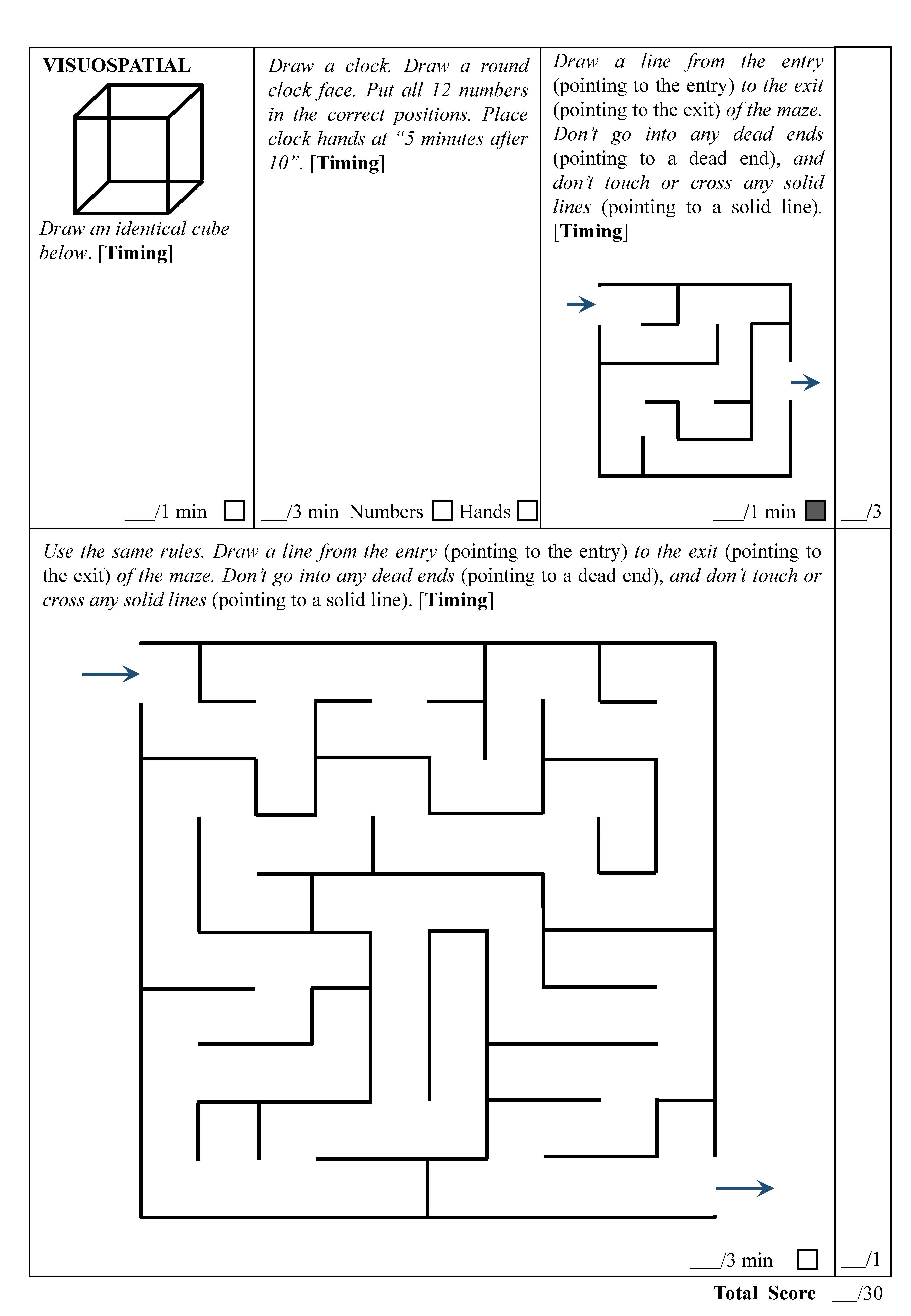
